# The Access and Integration of Midwives Mapping (AIMM) Study 2.0: examining impact of current regulatory environments on perinatal outcomes in the United States

**DOI:** 10.64898/2026.12.04.26369497

**Authors:** Alyssa Nunez, Kathrin Stoll, P. Mimi Bhatt (Niles), Mary Lawlor, Karen Jefferson, Indra Lusero, Melissa Cheyney, Timothy Fisher, Chuck W. Peek, Eugene Declercq, Saraswathi Vedam

## Abstract

Regulatory environments for midwifery practice have changed over the last decade, but we do not know if the current state of midwifery integration in the United States is associated with improved maternal and newborn outcomes.

**Methods:** We examined state statutes, regulatory documents, and databases, verified through expert consultation, to calculate midwifery integration (MISS) scores by state (2024–2025). To examine relationships between midwifery integration, density, and perinatal outcomes, we conducted correlational analyses and hierarchical linear regression. We accounted for variance explained by state-level proportion of Black births, a known determinant of regional disparities.

**Results:** MISS scores ranged from 82 (out of 100) in Maine to 23 in Nebraska. Regression analyses showed that states with higher proportions of Black births had worse outcomes, while midwifery integration contributed an additional 7.7% of the differences in rates of spontaneous vaginal birth, 7.9% in preterm birth, 8.5% in breastfeeding at birth, 9.0% in breastfeeding at six months, 9.0% in neonatal mortality, and 6.4% in infant mortality. Models including both midwifery integration and workforce density explained 60.2% of variation in spontaneous vaginal births, 38.3% in preterm birth, and 20.2% of maternal mortality.

**Conclusions:** Strengthening midwifery integration represents a critical, policy lever for improving maternal and newborn health and advancing equity.

**Key takeaways:**

- Higher state-level midwifery integration scores are significantly associated with optimal maternal-newborn outcomes, after accounting for variance explained by proportion of Black births in each state.
- Midwifery integration and workforce density play distinct but complementary roles. Integration reflects the policy and regulatory conditions that enable midwives to practice effectively, while workforce density reflects the capacity to deliver care.
- Expanding access to midwifery care within supportive, integrated systems represents a promising strategy for improving maternal and infant health in the United States.

## Introduction/Background

Despite being the highest healthcare spender among OECD countries (1), the United States continues to face a maternal health crisis marked by poorer outcomes than most high-resource nations. These health disparities are especially stark for Black and Indigenous women but are higher than other countries even among non-Hispanic White women (2–7). Multiple factors contribute to these outcomes, including whether a pregnancy is planned, sociodemographic characteristics such as maternal age, income, and education, preexisting medical conditions, and differential access to high-quality perinatal care (8,9). Social, economic, and geographic inequities are embedded in maternity care systems, and these profoundly shape birth outcomes, often producing long-lasting consequences for birthing people, infants, and families (10,11). This paradox—high spending coupled with poor outcomes—indicates fundamental structural problems in the organization, financing, and oversight of maternity care in the United States. These include hospital-based service monopolies (12,13), domination of physician-centered models of care (14,15), fragmented insurance coverage (16,17), and entrenched professional hierarchies that limit provider diversity and autonomy (18–20).

In response, researchers have called for greater investment in care models that prioritize equity, continuity, and cultural responsiveness (21). These models include midwife-led care, doulas, freestanding birth centers, group prenatal care, and pregnancy medical homes. Among the most promising, yet underutilized, strategy is expanding access to midwife-led care. Despite strong evidence demonstrating the effectiveness of midwifery care (15,22), midwives remain underutilized in the United States due to restrictive regulations (18,23), limited reimbursement (16), and persistent social stigma (24,25).

Recent research demonstrates that supportive state policy environments governing reimbursement, scope of practice, and educational opportunities shape the distribution and sustainability of the perinatal workforce, including greater access to midwives and fewer maternity care deserts (26). Individuals living in maternity care deserts and rural counties face substantially longer travel times to obstetric facilities, with severe inequities in travel distances for American Indian/Alaska Native (AIAN) people (27). Living in a maternity care desert has also been associated with significantly higher rates of maternal and pregnancy-related mortality (2,28). Nonetheless, existing workforce analyses tend to focus on policy supports and provider supply rather than on the broader integration of midwives within healthcare systems or the relationship between integration, workforce density, and maternal and infant outcomes.

### Midwifery Care in the United States

Midwifery offers a holistic, person-centered, and cost-effective model of care rooted in reproductive autonomy (15,29). In many high-income countries, including the United Kingdom, the Netherlands, and New Zealand, midwives are integrated into health systems as primary maternity care providers through supportive policy frameworks, reimbursement mechanisms, and interprofessional collaboration (30,31). These countries consistently report higher rates of midwife-led care and better maternal and infant outcomes than in the U.S. while spending less (15).

In contrast, midwifery practice in the United States remains fragmented, unevenly regulated across states, and often marginalized. Three primary midwifery credentials – Certified Nurse-Midwives (CNMs), Certified Midwives (CMs), and Certified Professional Midwives (CPMs) – are shaped by distinct educational pathways, scopes of practice, and licensure requirements. While CNMs are licensed in all states, CPMs and CMs face more limited and variable licensure status, contributing to a complex regulatory landscape that constrains access to care to these providers (32,33). Restrictive scope-of-practice laws, physician supervision requirements, and inadequate reimbursement limit midwives’ ability to practice autonomously and consistently across settings (14,16,18,23). These regulatory differences continue to shape public perceptions, institutional policies, and access to midwifery care (14,18,24).

Expanding access to midwifery services has therefore been identified as a potential strategy for improving equity in maternity care delivery, particularly in underserved communities and regions facing workforce shortages (21,34,35). However, the benefits of midwifery cannot be fully realized without enabling healthy regulatory environments across the care system (23,36). Integration refers not only to licensure, but to the extent to which midwives can practice to their full scope, collaborate with other providers, access reimbursement, and provide care across settings (23).

To better understand these dynamics, the Access and Integration Midwifery Mapping (AIMM) Study assessed the extent to which midwives are integrated into state healthcare systems (23). By examining regulatory environments, scope of practice, and access to care, the AIMM study provided critical insight into how enabling policy contexts shape both midwife density and maternal and infant health outcomes. The original AIMM study found that higher levels of midwifery integration were associated with improved maternal and newborn outcomes, including lower rates of cesarean births, preterm births, and neonatal deaths, as well as higher rates of spontaneous vaginal births and breastfeeding initiation. However, since the original data were collected in 2014–2015, substantial legislative and regulatory changes have occurred across states, altering the landscape of midwifery practice. The present study extends beyond measures of provider supply and supportive policy environments in recent workforce research (22) by examining how contemporary levels of midwifery integration and workforce density jointly relate to maternal and infant health outcomes and racial inequities across states. We conducted AIMM Study 2.0 to assess the current state of midwifery integration, equitable access to perinatal services, and impacts on perinatal outcomes in the United States.

## METHODS

This study builds on the AIMM methodology by updating the Midwifery Integration Scoring System (MISS) scores for all 50 states and the District of Columbia and by examining how midwifery integration has changed over time. In addition, we assess the relationships between updated integration scores, midwifery workforce density, racial composition of the birthing population, and maternal and newborn health outcomes, at the state level. Specifically, we address three questions: (1) has state-level midwifery integration changed over the past decade? (2) how are levels of midwifery integration associated with maternal and infant health outcomes? and (3) to what extent are integration and workforce density associated with outcomes among non-Hispanic Black birthing people? By updating the MISS and linking it to contemporary outcome data, this study provides a timely assessment of midwifery integration as a structural determinant of health and a potential lever for improving equity in maternity care.

This study received Institutional Review Board (IRB) exemption from the University of Florida (Protocol # ET00024267), as it involved minimal risk, was based on existing, regulatory, and population level data, and validated by adult professionals about non-sensitive, work-related and regulatory topics.

### Study procedures

We replicated the original AIMM study methods by first verifying relevant regulatory reforms in the statutes and rules, and then distributing a survey to state regulatory experts to capture the realities of implementation of those conditions. To ensure comparability with the original study, a multidisciplinary team of experts, including midwives, public health researchers, and policy specialists, reviewed the original survey instrument and retained its structure and core items, making only minor wording revisions to improve clarity. The AIMM 2.0 survey instrument (see S.1). was distributed between June 2024 and March 2025 via Qualtrics to midwifery regulatory and professional association board members, policy experts, legal consultants and clinicians with expertise in state regulatory environments. A total of 103 respondents participated, with representation from all states.

Most states had two experts with knowledge of the regulatory and practice landscape across credentials (CNM, CPM, CM). Any discrepancies in scoring within states were resolved by prioritizing responses from credential-specific experts and cross-referencing with state statutes, administrative codes, and regulatory documents.

### Study Measures

#### Midwifery Integration Scoring System (MISS)

The MISS, developed as part of the original AIMM study, provides a standardized measure of midwifery integration across states. A multi-disciplinary, national panel of experts identified seven domains that constitute integration: regulation, scope of practice, provider autonomy, self-governance, access to medications, mechanisms for quality assurance and monitoring, and unhindered access to referral providers across birth settings (23). Through a modified Delphi process, over 100 factors derived from state legislation, regulatory documents, and professional guidelines were refined to 50 key indicators (23) of midwifery integration into state health systems. Each indicator was weighted based on expert consensus regarding its relative importance. The final scoring system generated a composite score ranging from 0 to 100 for each state, with higher scores indicating greater integration of midwives into the healthcare system. Details on instrument development have been published (23).

The AIMM study (23) collected data through publicly available sources including state statutes, administrative codes, licensure regulations, Medicaid policies, and vital statistics data. A national survey of state-level regulatory experts and professional leaders assessed real world regulatory guidance and practice conditions across different midwifery credentials to validate state level MISS scores.

#### Perinatal outcomes

Outcome selection for the current analysis, AIMM 2.0, was guided by relevance to quality of care, cost-effectiveness, and health equity, as well as reliability of data sources. These measures included induction of labor and mode of birth (cesarean, VBAC, vaginal birth rates), infant health indicators (preterm birth, low birth weight, and breastfeeding at birth and at six months), mortality outcomes (neonatal, infant, maternal, pregnancy-related mortality) and severe maternal morbidity (37). Three new outcome measures – neonatal mortality, maternal mortality, and severe maternal morbidity (SMM) – were included in these analyses because the reliability and availability of these indicators in national data sources have improved since the original study. Maternal mortality refers to deaths during pregnancy or within 42 days of the end of pregnancy, whereas pregnancy-related mortality includes deaths during pregnancy or within one year of the end of pregnancy that are related to pregnancy. Of note, maternal mortality data were only available for 38 states during the study period, because when there are less than 10 numbers of deaths per year in any state data is suppressed to preserve anonymity. SMM captures serious maternal complications associated with childbirth and is identified using diagnosis and procedure indicators in hospital discharge data (37).

Secondary data sources, including CDC WONDER 2023-2024 data, the 2021 National Immunization Survey (38–40), and the 2022 Healthcare Cost and Utilization Project (41), provided information on midwifery utilization and maternal and newborn outcomes. Definitions of the perinatal outcomes and their measurement are provided in Supplemental Table 1.

#### Access and Density Metrics

To assess midwifery access and availability across states, the analysis includes both workforce density and care setting measures. The density of CNMs and CMs, and the density of CPMs, were calculated as the number of each type of midwife per 1,000 births in each state. The state-level density of CNM and CM data was obtained from the 2023 American College of Nurse-Midwives (ACNMs) Workforce Study (42) and the density of CPM data was obtained from the 2025 North American Registry of Midwives (NARM’s) CPM registry database (Brynne Potter, Executive Director, North American Registry of Midwives, personal communication, July 24, 2025).

### Data Analysis

#### Bivariate Analyses

We calculated Spearman’s rho correlation coefficients between continuous MISS integration scores and maternal and infant health outcomes for each state. Spearman’s rho was selected due to non-normal distributions observed across outcome variables. Given persistent inequities in maternal and infant health outcomes in the United States, to assess disparities, we also calculated all primary outcomes for the Non-Hispanic Black population.

Using data from national workforce sources, we calculated state-level midwife density. We also assessed consumer access to midwifery care across settings by examining the proportion of births attended by midwives in hospital and community (home and birth center) settings. We correlated MISS scores and midwife-attended birth rates across these settings.

#### Regression analyses

Finally, to account for the complex and structural nature of health disparities, we conducted hierarchical linear regression modeling. Models were constructed in a stepwise manner to examine the relative contributions of key predictors. Because the original study found that Black race accounted for significant variance in key outcomes (23), the current study first entered the proportion of Non-Hispanic Black births in each state, followed by MISS integration scores, to assess the independent contribution of midwifery integration to selected outcomes and to quantify that contribution, using the coefficient of determination (R²).

A second set of models paired the proportion of Non-Hispanic Black births with midwife density to further evaluate workforce effects in the context of structural inequities. In a third set of models, we assessed the extent to which midwifery integration and workforce density are associated with maternal and infant health outcomes, both independently and in combination, while accounting for underlying racial and structural differences across states.

## RESULTS

### MISS Scores

State midwifery integration scores ranged from 23 in Nebraska to 82 in Maine, with substantial regional variation across the United States (see Figure 1). States in the Northeast and West generally demonstrated higher levels of integration, while many Southern and Central states exhibited lower scores. No state achieved a maximum score of 100 which would indicate all types of credentialed midwives in the U.S. could practice to their full scope across settings.

**Figure 1.**
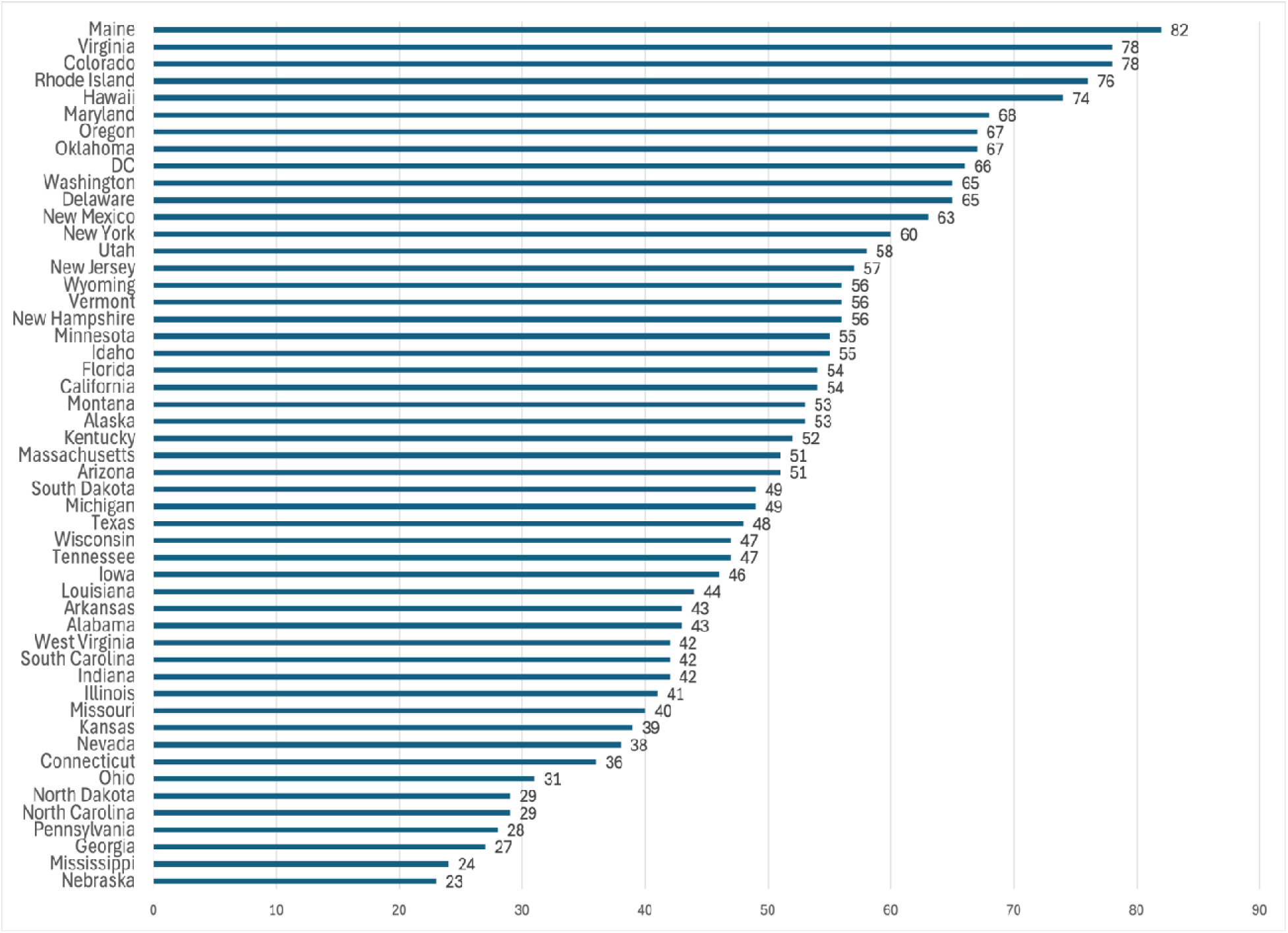
Rank-ordered integration scores for 50 states and Washington, DC (2024–2025)

Between the original AIMM study and the updated 2025 scores, most states experienced increases in integration, though the magnitude of change varied considerably (see Supplemental Figure 1).

### Perinatal outcomes

Higher midwifery integration scores were significantly correlated with better maternal and infant health outcomes (see S1). Higher proportions of births attended by midwives, were also significantly associated with improved outcomes. The proportions of midwife-attended births in hospitals and in community settings were each significantly associated with a range of optimal outcomes and reduced obstetric interventions (see Supplemental Table 2).

### Health disparities

The proportion of births attributed to Black birthing people was strongly associated with variation in maternal and infant outcomes across states (see Table 1). For example, the proportion of Black births explained 41.6% of the variance in preterm birth (p < .001), 57.8% of the variance in low birth weight (p < .001), 36.2% of the variance in infant mortality (p < .001), and 27.2% of the variance in maternal mortality (p < .001). Midwifery integration scores explained additional significant variance in several outcomes, including spontaneous vaginal birth (+7.7%, p < .01), preterm birth (+7.9%, p < .01), breastfeeding at birth (+8.5%, p < .01), breastfeeding at six months (+9.0%, p < .01), neonatal mortality (+9.0%, p < .01), and infant mortality (+6.4%, p < .01).

**Table 1.** Results from linear regression analysis of U.S. States showing variations in outcomes that can be explained by % black births and MISS scores and density of midwives, N=51.

|  |  | **Included in both Models** | **Model 1** |  | **Model 2** |  |
| Outcome | Outcome Year(s) | Variance explained by % Black birth (%) | Additional variance explained by MISS integration scores (%) | Total variance explained (%) | Additional variance explained by density of midwives (%) | Total variance explained. (%) |
|---|---|---|---|---|---|---|
| Spontaneous vaginal birth | Provisional 2024 | 20.1*** | 7.7** | 27.8 | 41.9*** | 62.1 |
| Preterm birth | Provisional 2024 | 41.6*** | 7.9** | 49.6 | 12.8*** | 54.4 |
| Low Birth Weight | Provisional 2024 | 57.8*** | 0.5 | 58.3 | 2.3 | 60.1 |
| VBAC | Provisional 2024 | 26.2*** | 1.2 | 27.5 | 16.6*** | 42.9 |
| Breastfeeding at birth | Provisional 2024 | 33.8*** | 8.5** | 42.3 | 11.9** | 45.7 |
| Breastfeeding at six months | 2021 | 16.8** | 9.0** | 25.8 | 22.2*** | 39.0 |
| Neonatal mortality | 2023 | 20.5*** | 9.0** | 29.5 | 8.5** | 29.0 |
| Infant mortality | 2023 | 36.2*** | 6.4** | 42.6 | 3.4 | 39.6 |
| Maternal mortality<sup>1</sup> | 2022-2024 | 27.2*** | 0.0 | 27.2 | 7.1 | 34.3 |

\*\*\*Correlation is significant at the 0.001 level (2-tailed).
\*\*Correlation is significant at the 0.01 level (2-tailed).
\*Correlation is significant at the 0.05 level (2-tailed).
Regression specifications: Hierarchical linear regression. The proportion of black births was entered in block 1 of each model. In Model 1, integration scores were added in the second block. In Model 2, density of midwives was entered in the second block.
<sup>1</sup> Maternal mortality data were available for 38 states due to data suppression for states with small numbers of maternal deaths.

### Regional variations in workforce

When accounting for racial composition, midwifery workforce density explained additional variance beyond the proportion of Black births (see Table 1). Density contributed substantially to spontaneous vaginal birth (+41.9%, p < .001), preterm birth (+12.8%, p < .001), VBAC (+16.6%, p < .001), breastfeeding at birth (+11.9%, p < .01), and breastfeeding at six months (+22.2%, p < .001). Contributions to neonatal mortality (+8.5%, p < .01), infant mortality (+3.4%, not significant), and maternal mortality (+7.1%, not significant) were smaller.

Midwifery integration and workforce density were both significantly associated with improved outcomes in state perinatal outcomes as a whole (see Table 2). Integration scores explained a moderate proportion of variance across outcomes, including spontaneous vaginal birth (14.2%, p < .01), preterm birth (18.3%, p < .01), breastfeeding at birth (17.7%, p < .01), and breastfeeding at six months (15.1%, p < .01). Midwife density contributed substantial additional explanatory power, for key outcomes, including spontaneous vaginal birth (+46.1%, p < .001), preterm birth (+20.0%, p < .001), VBAC (+29.1%, p < .001), and maternal mortality (+20.2%, p < .01).

**Table 2.** Results from linear regression analysis of U.S. States showing variations in outcomes that can be explained by MISS scores and density of midwives, N=51.

| **Outcome** | **Outcome Year(s)** | **Variance explained by MISS integration scores (R2)** | **Additional variance explained by density of midwives (R2)** | **Total variance explained** |
|---|---|---|---|---|
| Spontaneous vaginal birth | Provisional 2024 | 14.2** | 46.1*** | 60.2 |
| Induction | Provisional 2024 | 8.1* | 0.1 | 8.2 |
| Preterm birth | Provisional 2024 | 18.3** | 20.0*** | 38.3 |
| Low Birth Weight | Provisional 2024 | 6.3 | 14.8** | 21.1 |
| VBAC | Provisional 2024 | 5.3 | 29.1*** | 34.5 |
| Breastfeeding at birth | Provisional 2024 | 17.7** | 17.0*** | 34.7 |
| Breastfeeding at six months | 2021 | 15.1** | 22.3*** | 37.4 |
| Neonatal mortality | 2023 | 15.7** | 08.5* | 24.2 |
| Infant mortality | 2023 | 15.1** | 6.4 | 21.5 |
| Maternal mortality<sup>1</sup> | 2022-2024 | 3.1 | 20.2** | 23.3 |

\*\*\*Correlation is significant at the 0.001 level (2-tailed).
\*\*Correlation is significant at the 0.01 level (2-tailed).
\*Correlation is significant at the 0.05 level (2-tailed).
Regression specifications: Hierarchical linear regression. Integration scores were entered in block 1 of the model and density of midwives in the second block.
<sup>1</sup> Maternal mortality data were available for 38 states due to data suppression for states with small numbers of maternal deaths.

## DISCUSSION

We examined how changes in state regulatory environments over the last decade relate to midwifery integration, access to midwifery care, and perinatal outcomes. Our AIMM 2.0 study shows that state integration scores generally increased over the past decade, with some states making substantial gains. Despite this progress, no state achieved a fully integrated workforce across maternity care systems, and large regional disparities remain. These findings reinforce the impact of midwifery integration as reported by the original study (23), while highlighting the importance of supportive policies and sufficient midwifery workforce to realize improved outcomes.

Higher midwifery integration continues to be associated with higher rates of spontaneous vaginal birth and breastfeeding and lower rates of preterm birth, low birth weight and neonatal mortality. After controlling for the proportion of Non-Hispanic Black births, integration remained significantly associated with neonatal mortality, preterm birth, and breastfeeding at birth, with similar R^2^ values to the original study. In AIMM 2.0, we also identified associations between higher midwifery integration and lower infant mortality, as well as between greater midwife density and lower maternal mortality.

### Midwifery integration and perinatal outcomes

These findings align with global evidence demonstrating that midwifery-led, physiologic, and relationship-based models of care are linked to improved outcomes, enhanced patient autonomy and positive experiences of care (43–46). While these associations do not imply causation, they suggest that integration of midwives strengthens maternity care systems in ways that promote greater access to safe, effective, high-quality care.

Findings from this study align with prior research showing that integrated midwifery systems are associated with improved outcomes and reduced interventions (15,47–49), as well as international evidence demonstrating that increased midwife-to-birth ratios improve maternal and neonatal outcomes (22,50). However, consistent with more recent work, workforce expansion alone is insufficient without enabling regulatory and practice environments (18,51,52). Together, these findings highlight the complementary roles of midwifery integration and workforce density in shaping outcomes.

### Midwifery and perinatal inequities

Regression analyses indicate that the proportion of Black births remains a significant predictor of adverse outcomes across all outcomes, explaining substantial variance across states in preterm birth, low birth weight, neonatal and infant mortality, as well as breastfeeding. These findings reinforce a large body of literature demonstrating that racial disparities in maternal and infant health are driven by structural inequities, including unequal access to health care resources and insurance coverage, and differential treatment within healthcare systems (5,14,53–58). Importantly, midwifery integration and workforce density may mitigate some of these adverse outcomes. Recent patient-reported experience research suggests that expanding access to midwifery care—and especially care that is culturally concordant—may help reduce the persistent race-based inequities that begin at birth in the United States (59–61).

### Access to midwives

Where midwifery integration and workforce density are combined (see Figure 2) states report more optimal perinatal outcomes (see state report cards). Integration contributed modest but consistent increases in explained variance, while midwife density contributed substantially larger increases (see Tables 1 & 2). For several outcomes, including low birth weight (+14.8%, p < .01), VBAC (+29.1%, p < .001), and maternal mortality (+20.2%, p <0.01), density accounted for a larger share of variance than integration alone. This is notable given among high resourced countries, the U.S. has the highest rate of maternal deaths (7,62).

**Figure 2.**
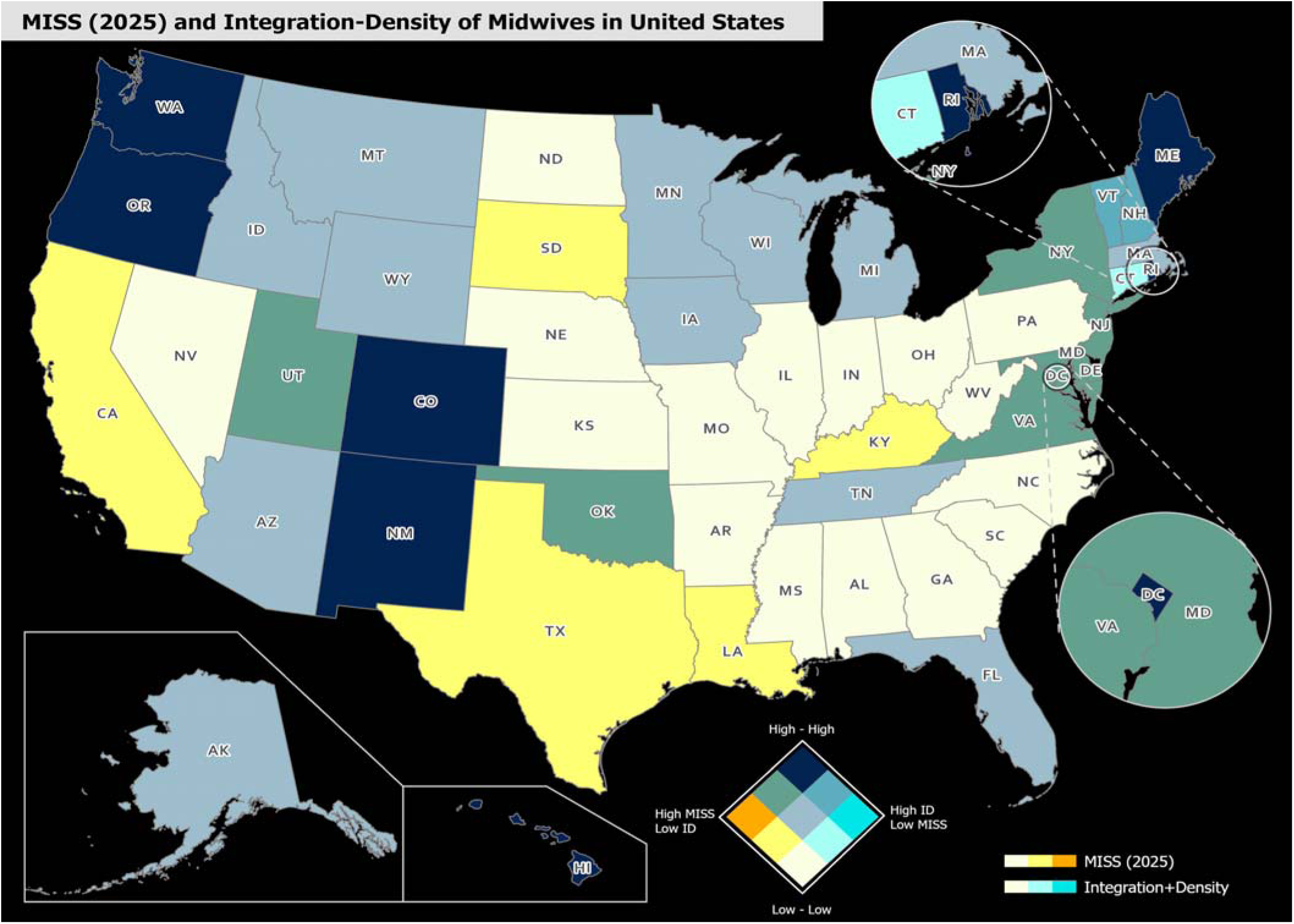
Map of Integration and Density of Midwives (2024/2025)

Our findings further show that greater access to midwives across birth settings is associated with improved outcomes. Higher proportions of midwife-attended births in both hospital and community settings were linked to increased spontaneous vaginal birth and breastfeeding, and decreased rates of preterm birth, low birth weight, and mortality indicators in states. Hospital-based midwifery care demonstrated particularly strong associations with reductions in preterm birth and maternal mortality, suggesting that integration within hospital settings may be especially important in the U.S. context.

Community births attended by midwives were associated with lower cesarean and NTSV cesarean rates, as well as higher rates of VBAC and breastfeeding. These findings are consistent with prior research demonstrating the benefits of midwifery care across settings (15,22,49,63), while also highlighting how birth setting and provider type are linked to outcomes.

### Strengths and Limitations

This current landscape analysis of midwifery integration in U.S. states and maternal and infant health outcomes can be used by policymakers to strengthen the enabling environments in which midwives work and increasing access to high quality maternity services (36). By synthesizing contemporary regulatory data, expanded outcome measures, and analyses of workforce density, this study confirms that midwifery integration could contribute to improvements in multiple key perinatal outcomes.

In contrast to our prior research, this study did not find significant associations between integration and cesarean birth, VBAC, or induction. Given overall trends in rising rates of interventions across maternity care systems in the United States (14,18,63) follow up studies are needed to understand these findings better. For example, midwives’ scope of practice may be limited by institutional governance structures, standardized protocols, and hierarchical decision-making systems that shape intervention practices (20,64–66). Institutional protocols, medico-legal concerns, and hierarchical power dynamics may limit the ability of midwives to influence these outcomes, even in more integrated systems (14). Moreover, the absence of intention-to-treat data for community births and transfers further complicates interpretation of negative associations with some outcomes such as cesarean.

Data for several outcomes, including maternal mortality, severe maternal morbidity, and pregnancy-related mortality were not available for Black births or all states. Therefore, it is difficult to determine whether additional factors, including the use of race-adjusted VBAC calculators and restrictive institutional policies and malpractice insurance products, limit access to VBAC, particularly for people of color (67). Finally, some survey respondents noted the complexity of their state’s policy environment, which may introduce measurement error into the integration scores despite efforts to verify responses.

Maternal mortality findings may have been limited by routine procedures for data suppression. Although including a wider range of years would have increased the number of states available for analysis, we restricted the analysis to 2022–2024 to maintain temporal alignment with the midwifery integration data, and to account for COVID-19 associated maternal mortality in 2020–2021. Future research examining state-level maternal mortality and SMM could aggregate data over more years.

At localized levels, such as hospitals and communities, variation in practice environments may more directly influence outcomes and is worthy of further measurement and investigation. Qualitative research examining the experiences of families who seek access to midwives could further illuminate how they navigate state-level regulatory barriers. Finally, more research is needed to examine the impact of midwifery integration and density on reducing racial disparities in outcomes (68).

## Health Policy Implications

From a policy perspective, these findings suggest that expanding and strengthening the midwifery workforce can contribute to improving maternal and infant health outcomes. Policies that support full scope of practice, Medicaid reimbursement, and access across birth settings may contribute to the cost-effectiveness of human resource allocation in the United States. Research has shown that policies supporting physiologic and person-centered birth practices, such as immediate skin-to-skin contact, delayed admission until active labor with in-home early labor support, and reduced reliance on unnecessary interventions, can improve outcomes while lowering healthcare costs (69,70). For example, improving immediate and prolonged skin-to-skin contact may save approximately $800 per birth (69). Because midwifery models of care emphasize physiologic birth, continuity of care, and judicious use of intervention, they can improve allocation of resources in strained maternity care systems.

However, midwifery integration and workforce expansion may improve outcomes and reduce disparities, but they cannot fully overcome the effects of entrenched social and structural inequities. Medicaid reimbursement policies, for example, shape access to midwifery care by influencing financial sustainability and workforce distribution (71–73). Regulatory environments, reimbursement policies, limited clinical training sites, and professional hierarchies all influence the extent to which midwives can practice to their full scope and impact outcomes (18,68,74,75).

The use of state-level data is valuable for capturing broad regulatory environments, but it necessarily masks important within-state variation in policy implementation, reimbursement issues, and clinical practice. Integration may differ substantially across hospitals, birth centers, and communities, meaning that state-level findings do not fully reflect how midwifery care operates on the ground in clinical practice. Hence, these efforts must be paired with broader strategies, perhaps with the support of state Perinatal Quality Collaboratives (76) to address enabling environments for practice which will drive utilization of midwifery care and hence access to care. Importantly, these findings demonstrate that both midwifery integration and workforce density play distinct but complementary roles. Integration reflects the policy and regulatory conditions that enable midwives to practice effectively, while workforce density reflects the capacity to deliver care.

The case of Washington, D.C. illustrates that both regulatory reform and implementation of new rules are necessary to demonstrate links between integration and outcomes. Although the District enacted legislation regulating CPMs (2020) and CMs (2021), contributing to a higher MISS score (+37), because implementation rules have not been finalized, recruitment of CPMs has been limited (77). As a result, the regulatory environment appears more enabling than actual access to midwifery care would suggest. This disconnect highlights how state-level indicators may capture policy intent rather than fully realized practice. To assess any changes in perinatal outcomes associated with access to midwives, data collection will have to occur after a reasonable time to account for the effects of increases in the state midwifery workforce.

## Conclusion

By linking midwifery integration to both workforce density and population-level outcomes, this study offers actionable evidence to inform efforts aimed at strengthening maternity care systems. The validated MISS is a valuable tool for tracking changes in regulatory environments over time and identifying areas for policy intervention. Expanding access to midwifery care within supportive, integrated systems represents a promising strategy for improving maternal and infant health in the United States. However, integration alone is insufficient to eliminate disparities. Policy efforts must therefore focus not only on expanding midwifery access and autonomy, but also on addressing broader social and structural inequities that influence health outcomes.

## Data Availability

All data produced in the present work are contained in the manuscript

## Acknowledgments

This study benefited from the expertise, guidance, and contributions of many individuals. We are grateful to the regulatory and midwifery practice experts who completed the survey and provided thoughtful feedback throughout the study, as well as to the authors of the original AIMM study whose foundational work made this research possible. We thank Jordana Frost of the Institute for Medicaid Innovation for providing resources and data on Medicaid coverage of midwifery services and Brynne Potter for providing data on Certified Professional Midwife density. We thank David Uribe who applied his data display expertise to our findings and created Figure 2. We also gratefully acknowledge Drs. Lindsey King, Tanya Koropeckyj-Cox, and Won-tak Joo for their guidance and feedback throughout the research process.

