## Supplementary figures and images for "The Access and Integration of Midwives Mapping (AIMM) Study 2.0: examining impact of current regulatory environments on perinatal outcomes in the United States"

### Supplemental Figure 1

Supplemental Figure 1. Integration change score from 2014/15 to 2024/25 (N=51)
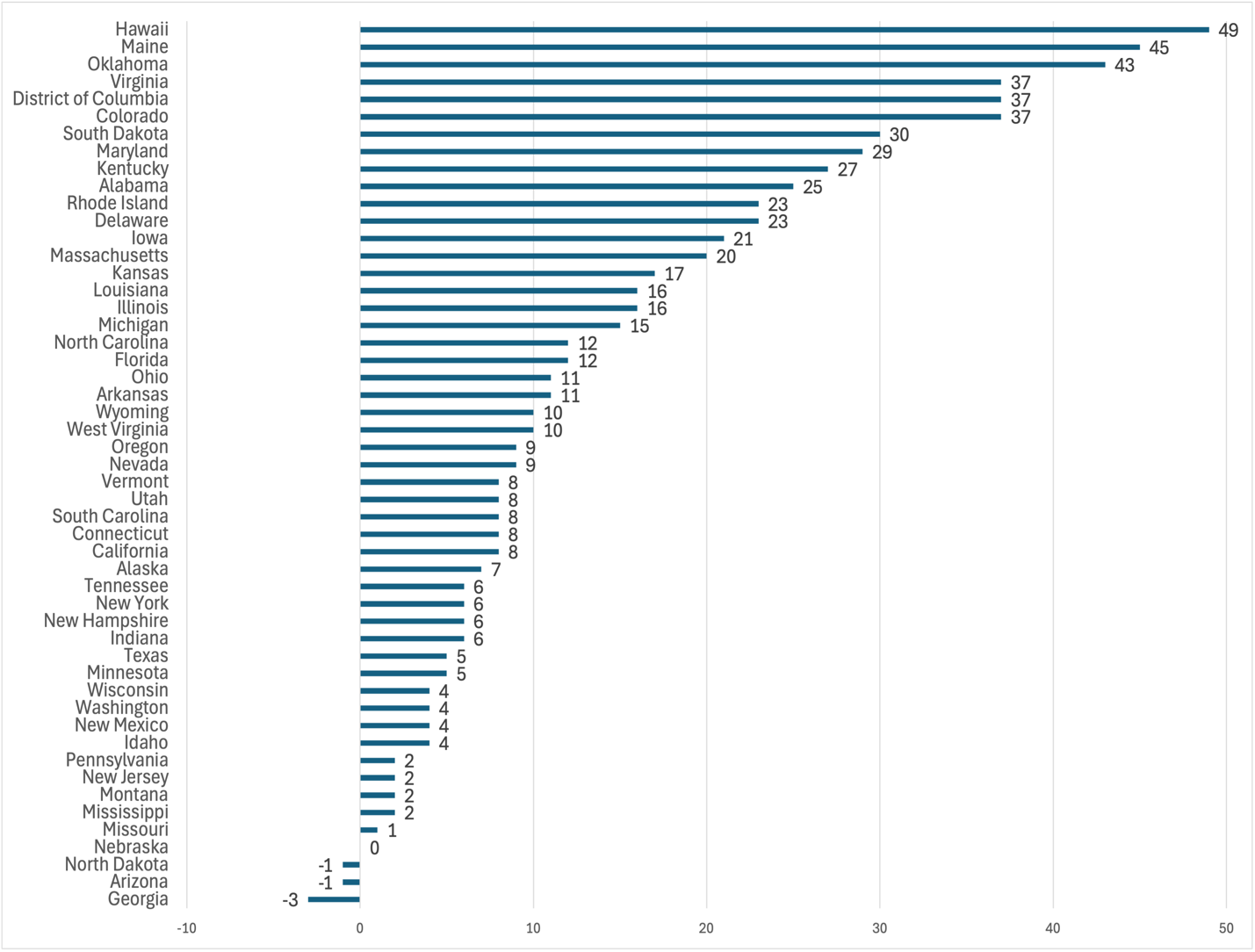
