## Supplemental Table 1 for "The Access and Integration of Midwives Mapping (AIMM) Study 2.0: examining impact of current regulatory environments on perinatal outcomes in the United States"

S1. Correlations between midwifery integration scores, U.S. States, Black births, and birth outcomes (n=51).

| **Outcomes** | **Outcome Year(s)** | **Definitions – CDC Wonder Database** | **Midwifery Integration State Scores** | **Black Births** |
| --- | --- | --- | --- | --- |
| Spontaneous Vaginal Birth | Provisional 2024^4^ | A vaginal birth without prior induction. | .506** | .509** |
| Vaginal Birth after Cesarean | Provisional 2024 | Vaginal birth after all types of prior Cesarean sections. | .227 | .161 |
| Induction | Provisional 2024 | All types of induction. | -.453** | -.387** |
| Preterm birth | Provisional 2024 | Births before 37 weeks gestation. | -.470** | -.530** |
| Low Birth Weight | Provisional 2024 | Babies weighing less than 2500 grams at birth. | -.241* | -.472** |
| Cesarean section | Provisional 2024 |  | -.148 | -.028 |
| Neonatal mortality | 2023 | Death within 27 days of birth per 1000 births in the year 2023. | -.420** | -.425* |
| Infant mortality | 2023 | Death within 1 year of birth per 1000 births in the year 2023 | -.414** | -.423** |
| Breastfeeding at birth | Provisional 2024 | Exclusive breastfeeding | .462** | .446** |
| Breastfeeding at 6 months | 2021 | Exclusive breastfeeding | .407** |  |
| Severe Maternal Morbidity^1^ | 2022 | See footnote | -.189 |  |
| Maternal Mortality Rate^2^ | 2022-2024 | See footnote | -.217 |  |
| Pregnancy Related Maternal Mortality^3^ | 2022-2024 | See footnote | -.158 |  |
| NTSV Cesarean sections | Provisional 2024 | nulliparous, term, singleton, vertex. | -.044 |  |

**Correlation is significant at the 0.01 level (2-tailed).

*Correlation is significant at the 0.05 level (2-tailed).

^1^ defined by HCUP using 21 diagnosis and procedure indicators representing serious, potentially life-threatening maternal complications during delivery hospitalization.

^2^ death while pregnant or within 42 days after delivery in the years 2022-2024.

^3^ death during pregnancy or within 1 year of the end of pregnancy from a pregnancy complication, a chain of events initiated by pregnancy, or the aggravation of an unrelated condition by the physiologic effects of pregnancy in the years 2022-2024.

^4^2024 data are provisional and may differ from final data following subsequent updates, corrections, and additional reporting.

**Source**: Authors, analysis of MISS scores, and data from CDCs Vital Statistics database (2024). Data for breastfeeding at 6 months was obtained from the 2021 National Immunization Survey.
