## Supplemental Table 2 for "The Access and Integration of Midwives Mapping (AIMM) Study 2.0: examining impact of current regulatory environments on perinatal outcomes in the United States"

S2. Correlations between births attended by midwives (in hospital and community birth settings) and birth outcomes, 2024 (n=51)

| **Outcomes** | **% of hospital births attended by all types of midwives.** | **% of community births attended by all types of midwives^1^** |
| --- | --- | --- |
| Spontaneous Vaginal Birth | .565** | .501** |
| Vaginal Birth after Cesarean | .365** | .324* |
| Induction | -.441** | -.140 |
| Preterm birth | -.576** | -.238* |
| Low Birth Weight | -.378** | -.324* |
| Cesarean section | -.180 | -.459** |
| Neonatal mortality | -.354** | -.074 |
| Infant mortality | -.354** | -.129 |
| Breastfeeding at birth | .459** | .239* |
| Breastfeeding at 6 months | .461** | .166 |
| Severe Maternal Morbidity | .026 | -.189 |
| Maternal Mortality Rate | -.388** | -.211 |
| Pregnancy Related Maternal Mortality | -.276* | -.209 |
| NTSV Cesarean section | -.010 | -.453** |

**Correlation is significant at the 0.01 level (2-tailed).

*Correlation is significant at the 0.05 level (2-tailed).

^1^ births occuring in freestanding birth centers, clinics, or at home.
